# Laundered Deaths: Reverse Causation, Estimands and the Implausible Hazard of Stopping GLP-1 Receptor Agonists

**DOI:** 10.64898/2026.12.08.26369977

**Authors:** James M. Brophy

## Abstract

**Background:** Observational studies have evaluated the association between drug discontinuation and adverse outcomes. A recent cohort study reported that discontinuing a glucagon-like peptide-1 receptor agonist (GLP-1 RA) in type 2 diabetics was associated with a hazard ratio (HR) of 4.81 for all-cause death. This raises three methodological lessons for drug discontinuation studies.

**Methods:** First, we compared the reported association with the randomised evidence on GLP-1 RAs, using cumulative mortality curves for a trial-like population. Second, we specified the estimand and, in a worked example with exact expected values, compared three ways of allocating person-time to discontinuation. We then defined the corresponding target trial. Third, we used Monte Carlo simulation (100 replications of 10,000 initiators per scenario) of a drug with no effect on any outcome to test whether the study’s design and classification rules could reproduce its results.

**Findings:** Inverted, the reported HR implies that continuing treatment reduces all-cause mortality by 79%, against the 12% reduction observed in placebo-controlled randomised trials. Applied to similar GLP-1 RA trial populations, it implies a projected 5-year mortality after stopping of 34%, three times that observed in placebo arms (11%). In the worked example, with no drug effect, the authors’ time-split allocation recovered the true rate ratio of 1, whereas assigning discontinuers’ earlier follow-up to discontinuation created immortal time favouring discontinuation. In the Monte Carlo simulation, when stopping was unrelated to health, the published design gave HRs of 0.78 to 0.96. When serious illness prompted stopping, it gave HRs of about 2 to 3 for death and near 1 for myocardial infarction or stroke, the pattern seen in the published data.

**Interpretation:** The reported association is better explained by reverse causation, in which deaths that follow illness-driven discontinuation are attributed to the discontinuation, than by loss of drug effect. Studies of discontinuation should check their estimates against randomised evidence, specify the desired estimand and the target trial before analysis, and use simulation to test whether their design can distinguish a true effect of discontinuation from the reasons people stop.

**What is new?:** *Key findings:* A published hazard ratio of 4.81 for death after stopping GLP-1 receptor agonists is incompatible with randomised efficacy evidence (HR 0.88 for continuing), is almost entirely confined to deaths, and is reproduced by simulating a drug with no effect when illness prompts stopping.

*What this adds to what was known:* Splitting person-time at discontinuation prevents immortal time bias but not reverse causation, and neither a lag nor accurate dates of stopping remove it. The estimand, and the target trial it implies, show that comparability must be established at the moment of stopping.

*What is the implication and what should change now:* Studies of drug discontinuation should benchmark their estimates against randomised evidence, state the estimand and target trial in advance, measure confounders at the time of stopping, and use simulation and cause-specific or negative-control outcomes to test whether their design can answer the question.

## Introduction

Most studies of drug *discontinuation* are observational, and people who stop a drug may differ from those who continue in ways that records rarely capture. They may have developed side effects, a new illness, frailty or a limited life expectancy, and the decision to stop is often a consequence of declining health rather than its cause. This is reverse causation, also called protopathic bias. A seminal example is the Coronary Drug Project where men who took less than 80% of their *placebo* had a 5-year mortality of 28.3%, against 15.1% among those who took it faithfully, the classic illustration of the healthy adherer effect (1). If non-adherence to an inert pill marks a poorer prognosis, so too may stopping an active drug, independently of any actual drug effect.

In a previous paper we showed how a design error, immortal time, can “launder” survival into the exposed group and manufacture large protective associations between GLP-1 receptor agonists (GLP-1 RAs) and cancer outcomes (2). Here we examine the mirror image, how deaths can be laundered into a *discontinuation* group, producing large harmful associations with stopping. The example is a recent cohort study from 301 Italian diabetes clinics, which reported that discontinuing a GLP-1 RA was associated with a hazard ratio (HR) of 2.03 (95% CI 1.92 to 2.14) for the composite of myocardial infarction (MI), stroke or death, and of 4.81 (4.39 to 5.26) for death from any cause (3).

The study is useful precisely because it avoided the error examined in our earlier paper. Its authors recognised the risk of immortal time bias and, following Suissa (4), split each discontinuer’s follow-up at the date of discontinuation. Their result is therefore not explained by immortal time. We use it to illustrate three lessons that apply to any study of drug discontinuation. First, prior randomised evidence sets bounds on plausible effects. Second, the estimand must be specified before the design, because it determines how person-time and deaths are counted. Third, simulation can show whether a design is able to distinguish a drug effect from the reasons people stop.

## The study

The authors identified 80,302 people with type 2 diabetes and no cardiovascular disease who started a GLP-1 RA between 2005 and 2024 (3). People still receiving the drug at their last clinic visit were classified as persistent users (39.5%), and people with no prescription at two consecutive visits as discontinuers (60.5%). After 1:1 propensity score matching on six variables measured at initiation (age, sex, body mass index, HbA1c, diabetes duration and sulfonylurea use), 28,713 people remained in each group. Follow-up time of discontinuers was split at the date of discontinuation. Time before that date was counted as on-treatment person-time and time after it as discontinuation person-time. Event counts and person-years are reproduced in Table 1.

**Table 1:**
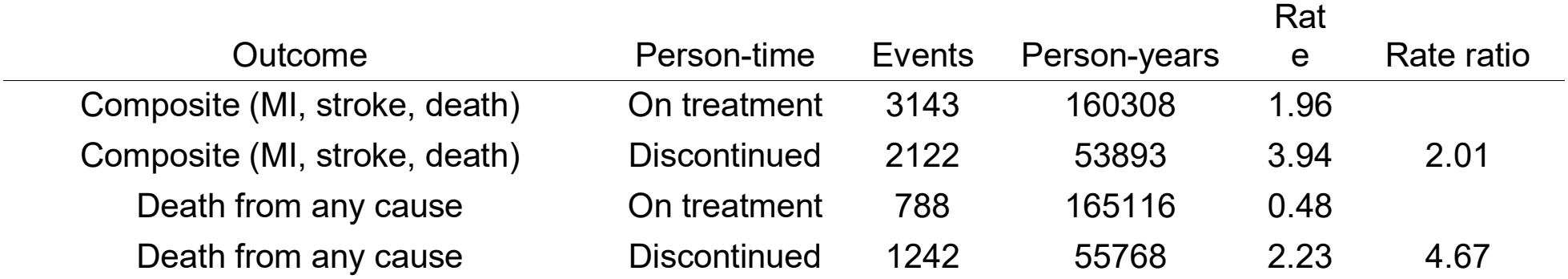
Events and person-years in the propensity-matched cohort of Ceriello et al. (Supplementary Table 2). Rate = events / person-years × 100, for example 788 / 165,116 × 100 = 0.477 deaths per 100 person-years on treatment, shown as 0.48. The rate ratio is the crude ratio of the discontinued to the on-treatment rate, for example 2.227 / 0.477 = 4.67 for death, close to the published adjusted hazard ratio of 4.81.

## Lesson 1: prior evidence sets the bounds

### The magnitude of the association

A hazard ratio of 4.81 for stopping implies a hazard ratio of 1/4.81 = 0.21 for continuing, which is a 79% reduction in all-cause mortality. In a meta-analysis of eight placebo-controlled cardiovascular outcome trials of GLP-1 RAs in 60,080 patients with type 2 diabetes, the reduction in all-cause mortality was 12% (HR 0.88, 95% CI 0.82 to 0.94) (5). On the log-hazard scale, the observational estimate is about twelve times the randomised one (log(0.21) / log(0.88) = −1.57 / −0.13 ≈ 12).

Figure 1 translates the two estimates into cumulative mortality for a population like that of REWIND, a placebo-controlled trial of dulaglutide in type 2 diabetics in which two thirds of participants had no cardiovascular disease (6). If stopping a GLP-1 RA simply removes its benefit, the hazard after stopping returns to that of placebo, and the curve for people who stop must lie between the curves for continued treatment and placebo, which at 5 years differ by about one percentage point (9.9% versus 11.1%) (5). The reported hazard ratio instead implies a 5-year mortality of 34% for people who stop after one year, about three times that with placebo. Stopping at one year is an arbitrary choice, made only so that the calculations can be shown in full. In practice people stop at any time, and the conclusion does not depend on when. With the reported hazard ratio, stopping at two or three years gives 5-year mortalities of 29% and 23%, still well above placebo, whereas if stopping only removes the benefit, mortality stays between the continued and placebo curves whenever stopping occurs. Taken at face value, people who start a GLP-1 RA and then stop it apparently fare far worse than people who never started.

**Figure 1:**
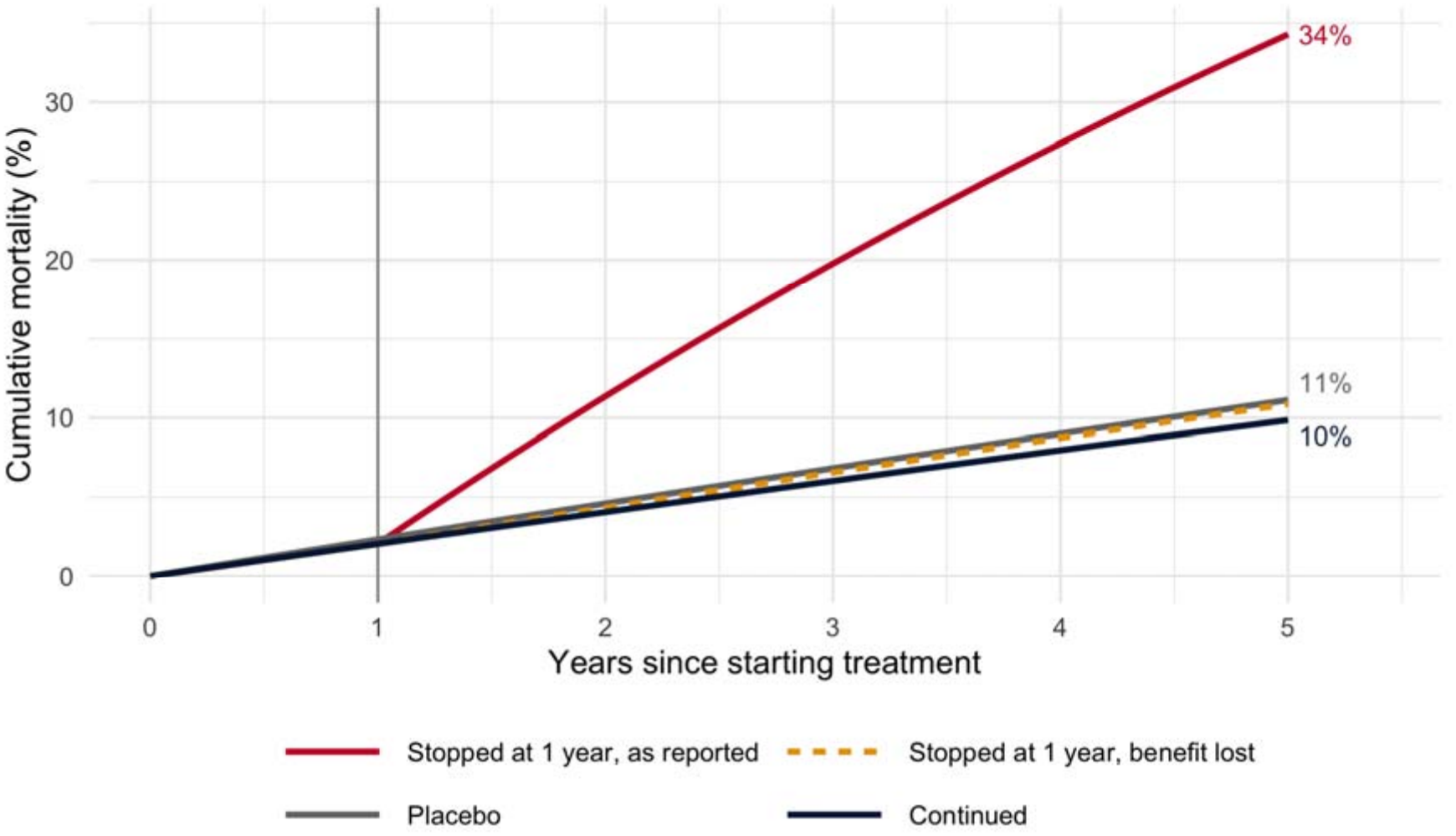
Cumulative mortality for a population like that of REWIND. Placebo: REWIND placebo-arm mortality. Continued: hazard ratio 0.88, from the meta-analysis of placebo-controlled trials. Stopped at 1 year (vertical line): either the benefit is lost and the hazard returns to that of placebo (dashed), or the hazard becomes 4.81 times that on treatment, as reported by Ceriello et al.

The curves in Figure 1 assume constant hazards, where cumulative mortality at time *t* is 1 - exp (-*H*) and the cumulative hazard is *H* = *λt* (so the constant hazard rate is *λ* = -ln(1 - mortality)/*t*). Using the REWIND placebo arm, in which 592 of 4,952 participants died over a median follow-up of 5.4 years, the placebo hazard is -ln(1 - 592/4,952)/5.4 = 0.0236 deaths per person-year. The hazard with continued treatment is 0.88 times this, 0.0207. After stopping at one year, the hazard either returns to 0.0236 (benefit lost) or becomes 4.81 × 0.0207 = 0.100 (as reported). When the hazard changes, *H* is the sum of each hazard multiplied by the time spent at it. For the reported curve at 5 years, *H* = 0.0207 × 1 + 0.100 × 4 = 0.420, so mortality is 1 − exp(−0.420) = 34%.

That would require stopping to cause harm, through a withdrawal effect about an order of magnitude larger than the drug’s benefit on the log-hazard scale. No randomised trial has withdrawn a GLP-1 RA and followed cardiovascular outcomes, but the available evidence points the other way. In the off-treatment extension of the STEP 1 trial, a year after semaglutide was stopped participants had regained two thirds of their weight loss and most cardiometabolic risk factors had moved back towards, not beyond, their baseline values (7). In a target trial emulation of 132,551 US veterans starting a GLP-1 RA, those who stopped after 6 to 18 months had a 3-year risk of major cardiovascular events close to that of people who started a sulfonylurea instead, and two years off the drug, compared with continuing it, was associated with an incidence risk ratio of 1.22 (8). Both are consistent with the “benefit lost” curve of Figure 1, and neither is consistent with a mortality HR of 4.81.

### Clues in the published data

The study’s own numbers contain two further clues. First, the on-treatment person-time was unusually healthy. Its death rate was 0.48 per 100 person-years, about a quarter of the rate of roughly 2.0 among participants assigned to dulaglutide in REWIND (536 deaths among 4,949 participants over a median of 5.4 years, 536 / (4,949 × 5.4) × 100), whereas the rate after discontinuation, 2.23, was close to the REWIND figure. A primary-prevention cohort would be expected to have a somewhat lower death rate than REWIND, in which almost a third of participants had cardiovascular disease, but not one four times lower. Conversely, the rate after discontinuation matched that of this higher-risk trial population. It is the on-treatment person-time, not the discontinuation person-time, whose mortality is implausible.

Second, the excess was almost entirely in deaths. Subtracting deaths from composite events gives an approximate rate of non-fatal MI or stroke of 1.47 per 100 person-years on treatment, (3,143 − 788) / 160,308 × 100, and 1.63 after discontinuation, (2,122 − 1,242) / 53,893 × 100, a ratio of about 1.1 (approximate, because a death after a non-fatal event is counted as a death but not in the composite). Loss of protection against atherosclerosis would raise non-fatal infarcts and strokes, whereas illness that prompts stopping and then causes death would raise deaths alone.

## Lesson 2: the estimand determines the design

### Three ways of counting person-time

It might be argued that the time before discontinuation belongs to the discontinuer. A patient who stops after one year and dies two years later has followed a “stop” strategy for three years, not two. This is correct as a description of the strategy, but implementing it requires information the data do not contain, specifically each person’s intended strategy at time zero. In the record, a person who planned to stop at one year but died at six months looks exactly like a person who planned to continue. Table 2 compares three allocations in a worked example, a hypothetical cohort in which the drug has no effect, using exact expected values rather than simulated data. The cohort has 2,000 initiators with a constant death rate of 0.10 per person-year, half of whom *“plan”* to stop at one year, followed for three years. As in Figure 1, the one-year stopping time is arbitrary, and any other time gives the same qualitative result.

1. **Strategy comparison.** Everyone who plans to stop is in the “stop” group from time zero, including the 95 planners who die before they can stop. This is how a randomised trial of “stop at one year” versus “continue” would count them. It requires knowing each person’s plan.
2. **Time split** (the authors’ method). Each person’s time is on-treatment until stopping and off-treatment afterwards.
3. **Retrospective rule.** People *seen* to stop are moved, with all their earlier follow-up, to the discontinuation group. People who die before stopping remain persistent, because nothing in the record distinguishes them from people who planned to continue.

**Table 2:** Worked example: three allocations of person-time in a hypothetical cohort with no drug effect (2,000 initiators, death rate 0.10 per person-year on or off the drug, half planning to stop at 1 year, 3 years of follow-up, expected values). The Deaths and Person-years columns show how each total is built from the components explained in the note below. Rates per 100 person-years. Only allocations 2 and 3 can be computed from routinely collected data.

| Allocation | Group | Deaths | Person-years | Rate | Rate ratio | Estimand |
|---|---|---|---|---|---|---|
| 1. Strategy comparison | Continue | 259 | 2,592 | 10.00 | 1.00 | Causal contrast of the two strategies |
|  | Stop at 1 year | 95 + 164 = 259 | 952 + 1,640 = 2,592 | 10.00 |  |  |
| 2. Time split | On treatment | 259 + 95 = 354 | 2,592 + 952 = 3,544 | 10.00 | 1.00 | On- vs off-treatment hazards, causal only without time-varying confounding |
|  | Off treatment | 164 | 1,640 | 10.00 |  |  |
| 3. Retrospective rule | Persistent | 259 + 95 = 354 | 2,592 + 47 = 2,639 | 13.43 | 0.48 | None (groups defined by surviving to a future event) |
|  | Discontinued | 164 | 905 + 1,640 = 2,545 | 6.44 |  |  |

**Note to Table 2.** All numbers are expected values under a constant death rate of 0.10 per person-year, so the table can be checked by hand. With a constant rate, the probability of dying within *t* years is 1 – exp(–0.10 × *t*), not 0.10 × *t*. This is why about 95, not 100, of the 1,000 planners die in the first year: 1,000 × (1 – exp(–0.10 × 1)) = 95.2. As people die they stop contributing person-time, so the number at risk, and with it the number of deaths, falls over the year. The expected person-time over an interval is the expected deaths divided by the rate, so the planners’ first year contributes 95.2 / 0.10 = 952 person-years. The table is built from three components, shown here to one decimal place and rounded to whole numbers in the table:
• **Planned continuers:** 1,000 × (1 – exp(–0.10 × 3)) = 259.2 deaths in 259.2 / 0.10 = 2,592 person-years over 3 years.
• **Planners before their stopping time** (still on the drug): 95.2 deaths in 952 person-years. Of these person-years, 905 belong to the 905 who survive to stop (904.8 × 1 year), and the remaining 952 – 905 = 47 to the 95 who die, each of whom lived on average 0.49 years (95.2 × 0.492 = 46.8). The average is just under half a year, rather than exactly half, because more people are alive, and so able to die, early in the year than late.
• **Planners after stopping:** the 905 survivors have 2 years of further follow-up, giving 904.8 × (1 – exp(–0.10 × 2)) = 164.0 deaths in 164.0 / 0.10 = 1,640 person-years.
The three allocations combine these components differently. The strategy comparison assigns all the planners’ deaths and person-time to “stop”. The time split assigns the planners’ pre-stopping deaths and person-time to “on treatment”. The retrospective rule leaves the 95 early deaths and their 47 person-years with the persistent group but moves the survivors’ 905 death-free person-years to the discontinuation group. This immortal time lowers the discontinuers’ rate to 6.44 and raises the persistent rate to 13.43, giving a rate ratio of 0.48 when the truth is 1.

Allocations 1 and 2 recover the true rate ratio of 1. The note to Table 2 shows every step of the arithmetic, so the result can be checked by hand. Allocation 3 gives 0.48, because the discontinuation group gains 905 person-years in which none of its members could die, while the deaths of that period are assigned to the persistent group. This is immortal time bias (9), and in a discontinuation study it favours *discontinuation*, because it is the discontinuers who must survive to qualify. The time split, the method the authors used, avoids immortal time bias and recovers the truth in this cohort, which by construction has no time-varying confounding.

### The estimand

The three allocations answer different questions, and one, paradoxically, answers none. In the estimands framework, a study’s target is defined by its population, treatments, outcome, summary measure and the handling of intercurrent events (10). In a discontinuation study the decisive intercurrent event is death before the planned stopping time. The strategy comparison counts it as part of the “stop” strategy and estimates the causal contrast that patients and clinicians ask about, namely what happens if I stop compared with if I continue. The time split counts it as an on-treatment death and estimates a contrast of hazards in on- and off-treatment person-time, which equals the causal contrast only if, at each moment, people who stop are comparable to those who continue. The retrospective rule has no coherent estimand, because one group is defined by surviving to a future event and the other is not.

The published study did not state its estimand. Its analysis corresponds to the time split. Its group labels and its propensity score, which matched *people* by their eventual exposure status rather than person-time, correspond to the retrospective rule. And its interpretation addresses the clinical question of whether patients should stop, which only the strategy comparison answers.

### The target trial

Specifying the estimand leads directly to the target trial that would estimate it (11,12). Table 3 sets out that trial, its emulation and the published design (3), with the likely consequence of each divergence for the hazard ratio of stopping versus continuing. Two differences stand out. First, the decision being studied is made at discontinuation, often years after initiation, but eligibility, time zero and the propensity score were all fixed at the first prescription. If sicker people stop, comparability must be established at the moment of stopping, with confounders measured then, such as recent admissions, weight loss, declining renal function and new diagnoses. The paper’s own supplementary data show such changes, with more insulin use and lower eGFR at discontinuation than at initiation (3). Second, the per-protocol contrast of the strategies can be estimated by sequential trials, one starting at each visit at which stopping is possible (13), or by cloning, censoring and weighting (14). Both align eligibility, assignment and time zero, and so remove immortal time by construction. Neither removes confounding by the reasons for stopping unless those reasons are measured.

**Table 3:** The target trial for stopping a GLP-1 RA, its emulation, the published design of Ceriello et al. (3), and the likely consequence of each divergence for the hazard ratio of stopping versus continuing.

| Component | Target trial | Emulation | Published study (3) | Consequence of the divergence |
|---|---|---|---|---|
| Eligibility | Type 2 diabetes, currently taking a GLP-1 RA, no cardiovascular disease | The same, assessed at each clinic visit | Assessed at the first prescription | Health at the time of stopping plays no part in eligibility |
| Strategies | Stop now versus continue | Stop within a grace period (e.g. 3 months) after an eligible visit versus continue | Not defined, groups by eventual exposure status | Groups defined by a future event invite immortal time, which favours stopping (HR < 1). The time split avoided this in the analysis |
| Assignment | Random | Adjustment for confounders measured at the time of the decision<sup>a</sup> (admissions, weight loss, eGFR, new diagnoses) | Propensity score from six variables at initiation | Illness that prompts stopping is not measured, so reverse causation favours continuing (HR > 1). Probably the largest bias |
| Time zero | Randomisation | The eligible visit | First prescription | Not aligned with the decision. The two-visit definition of stopping creates a short immortal window favouring stopping (HR < 1, Table 5) |
| Date of stopping | Known exactly | Date of the last prescription plus the grace period | First or second of two consecutive visits without a prescription (not stated) | Dates misclassified by months, which diluted the contrast towards 1 in the simulation (Table 5) |
| Outcomes | MI, stroke, cardiovascular and non-cardiovascular death | The same | Composite and all-cause death | No bias in itself, but without causes of death the excess cannot be attributed to loss of cardiovascular protection |
| Causal contrast | Per-protocol effect of stopping versus continuing | Sequential trials, or cloning, censoring and weighting | On- versus off-treatment person-time | Equals the causal contrast only without time-varying confounding, which the assignment row makes unlikely |

<sup>a</sup> The confounders are time-varying. They are updated at each clinic visit and measured at the moment the decision to stop or continue is made, not at initiation.

## Lesson 3: simulation as a test of the design

### Methods

To answer whether the published design could produce the published pattern without any drug effect, we simulated cohorts of GLP-1 RA initiators in which the drug affected neither death nor MI or stroke, so that every true hazard ratio was 1. Possible follow-up was 1 to 8 years (staggered entry). While well, the death rate was 0.007 per person-year. A serious illness was modeled to occur at a rate of 0.025 per person-year, after which the death rate was assumed to increase to 0.5 per person-year. Non-fatal MI or stroke were modeled to occur at 0.012 per person-year, independently of everything else. Everyone stopped the drug at a rate of 0.2 per person-year for reasons unrelated to health. In scenario A this was the only reason for stopping. In scenario B (sick stopping), people who fell ill also stopped at a high rate (3.0 per person-year, a median of about three months after onset of illness). These values are illustrative rather than estimated from the study. They were chosen so that overall mortality in the simulated cohorts, about 2.2 per 100 person-years, was close to that in REWIND (6). The aim is to show that the published pattern can arise without any drug effect, not to estimate how much of it does. All parameters are listed in Table 4.

**Table 4:** Simulation parameters. A rate of r per person-year means that, among people at risk, the event occurs on average r times per person-year of follow-up, so the median time to the event is ln(2) / r.

| Parameter | Value | Interpretation |
|---|---|---|
| Drug effect on death or MI/stroke | None | Every true hazard ratio is 1 |
| Possible follow-up | Uniform, 1 to 8 years | Staggered entry, as in a clinical registry |
| Death rate while well | 0.007 per person-year | About 0.7% die each year |
| Onset of serious illness | 0.025 per person-year | About 2.5% become seriously ill each year |
| Death rate once ill | 0.5 per person-year | Half of those who fall ill die within ln(2) / 0.5 ≈ 1.4 years |
| Non-fatal MI or stroke | 0.012 per person-year | Independent of illness, death and the drug |
| Stopping for reasons unrelated to health | 0.2 per person-year | Both scenarios |
| Additional stopping once ill | 0 (scenario A), 3.0 per person-year (scenario B) | In B, half of those who fall ill stop within ln(2) / 3 ≈ 3 months |
| Clinic visits | Every 4 months | Attended with probability 0.9 when well and 0.7 when ill |
| Replications | 100 of 10,000 initiators per scenario | Results reported as medians and 2.5th to 97.5th percentiles |

**Note to Table 4.** With a constant rate *r*, the proportion of people who have had the event by time *t* is 1 − exp(−*r* × *t*). Half have had it when exp(−*r* × *t*) = 0.5, that is, when *t* = ln(2) / *r*, where ln(2) ≈ 0.69 is the natural logarithm of 2. For example, with *r* = 3 per year, *t* = 0.69 / 3 = 0.23 years, or about 3 months, and with *r* = 0.5 per year, *t* = 0.69 / 0.5 ≈ 1.4 years.

Clinic visits were scheduled every four months and attended with probability 0.9 when well and 0.7 when ill, and a prescription was recorded if the person was still on the drug. The published rules were then applied. People were persistent if a prescription was recorded at the last visit, discontinued if no prescription was recorded at two consecutive visits, and excluded if there was a single prescription with less than 12 months observed. The people the rules retained, persistent users and discontinuers, form the analysed cohort. Because the paper does not state whether discontinuation time starts at the first or second visit without a prescription, both were used, and we call this choice the *date rule*. Each scenario was analysed in four ways, each with a Cox model on time since the first prescription. (i) The *published time split* used the recorded date of discontinuation, as in the paper. (ii) The *lagged time split* counted the first year after the recorded date as on-treatment time. Exposure lags are a common remedy for reverse causation and protopathic bias, on the reasoning that deaths soon after stopping reflect the illness that prompted it rather than the stopping itself (15), and we asked whether such a remedy would remove the bias here. (iii) The *retrospective rule* moved people seen to stop, with all their earlier follow-up, to the discontinuation group, as in Table 2. (iv) The *oracle time split* is an all-knowing version of (i). It uses each person’s true date of stopping, information no real study has, and so shows how much bias remains once misclassification of the date of stopping is removed. Analyses (i) and (ii) depend on the date rule, that is, on whether discontinuation time starts at the first or the second visit without a prescription. Analyses (iii) and (iv) do not, because they do not use the recorded date of stopping. Analysis (i) was also applied to non-fatal MI or stroke. We ran 100 replications of 10,000 initiators per scenario and report the median and the 2.5th and 97.5th percentiles of the estimates.

### Results

Results are summarised in Table 5, which uses the rule that starts discontinuation time at the second visit without a prescription, and in Figure 2, which also shows the first-visit rule and the 95% simulation intervals. When stopping was unrelated to health (scenario A), the published time split gave a median hazard ratio for death of 0.96, close to the truth. With the first-visit rule it gave 0.78, because the two-visit definition creates a short immortal window in which a discontinuer must survive to the second visit to qualify. The retrospective rule gave 0.37, the immortal time bias of Table 2.

**Figure 2:**
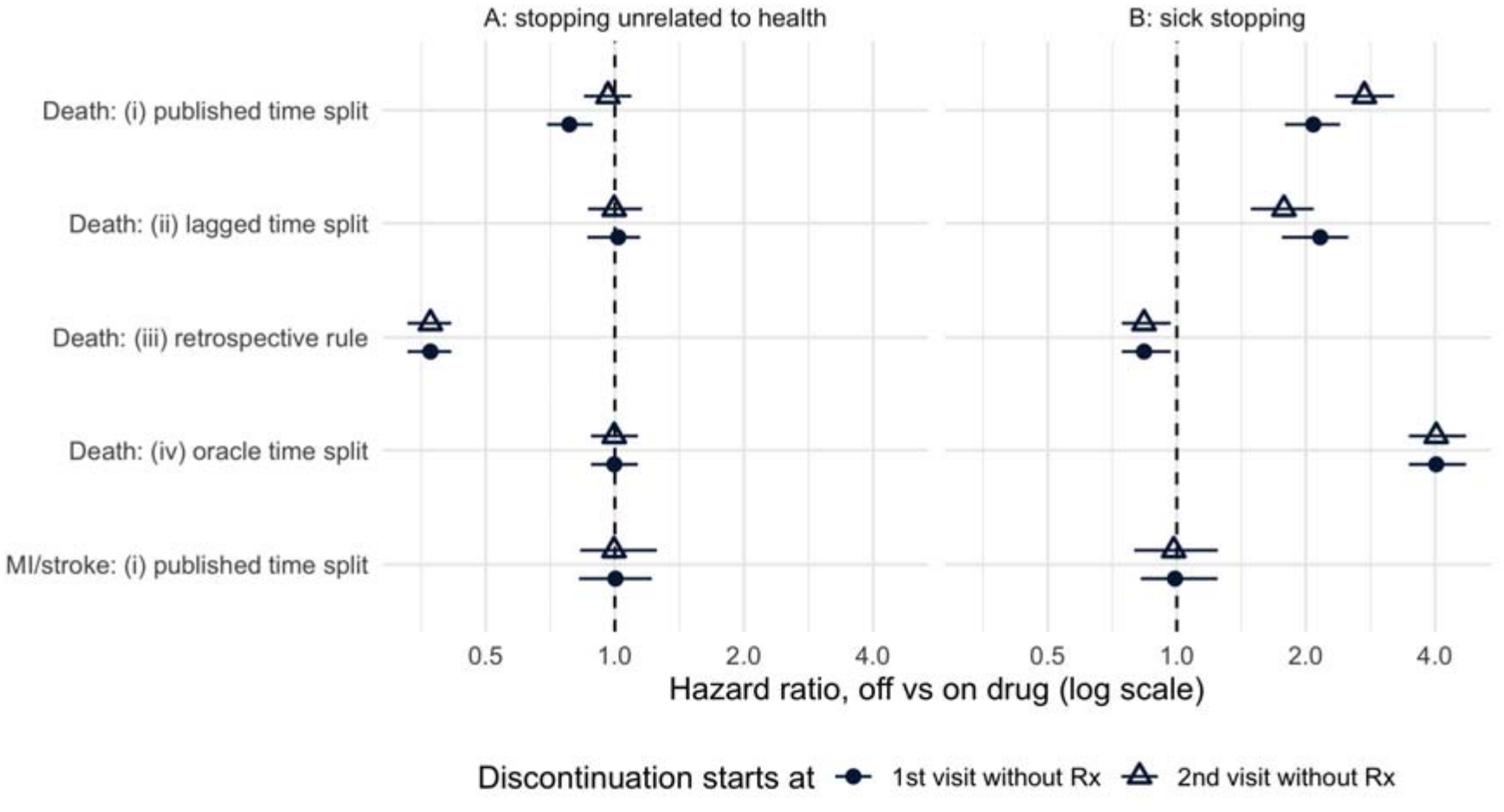
Hazard ratios across simulation replications with no drug effect (true HR = 1, dashed line). Points are medians and bars 95% simulation intervals. Circles and triangles show discontinuation time starting at the first or second visit without a prescription. Log scale.

**Table 5:** Simulation of a drug with no effect (scenario A, stopping unrelated to health, and scenario B, illness prompts stopping), compared with the published study. A hazard ratio of 1 means no difference. Simulated values are medians of 100 replications of 10,000 initiators, with discontinuation time starting at the second visit without a prescription. Results with the first-visit rule, and all 95% simulation intervals, are in Figure 2. The analysed cohort is the people retained by the published classification rules, persistent users and discontinuers, after excluding those with a single prescription and less than 12 months of follow-up and those whose status was uncertain. For the published study it is the propensity-matched cohort. In the last row, a ratio below 1 means that on-treatment person-time had a lower crude death rate than the analysed cohort as a whole. Even in scenario A this ratio is below 1, because off-treatment time comes later in follow-up, when more people have fallen ill and the death rate is higher. The hazard ratios compare people at the same time since starting and so are not affected.

|  | A: stopping unrelated to health | B: illness prompts stopping | Published study |
|---|---|---|---|
| **Hazard ratio for death, off versus on treatment (true value 1)** |  |  |  |
| (i) Published time split, recorded stopping date | 0.96 | 2.74 | 4.81 |
| (ii) Lagged time split, first year after stopping counted as on treatment | 1.00 | 1.78 | Not reported |
| (iii) Retrospective rule, stoppers’ earlier follow-up assigned to stopping<sup>a</sup> | 0.37 | 0.84 | Not reported |
| (iv) Oracle time split, true stopping date (not knowable in practice) | 1.00 | 4.03 | Not knowable |
| **Non-fatal MI or stroke, off versus on treatment (true value 1)** |  |  |  |
| (i) Published time split, hazard ratio | 1.00 | 0.98 | 1.11<sup>b</sup> |
| **Death rate in on-treatment person-time relative to the analysed cohort** |  |  |  |
| Ratio of death rates | 0.89 | 0.57 | 0.52<sup>c</sup> |

<sup>a</sup> This analysis compares people rather than person-time, and so builds in immortal time (Table 2).
<sup>b</sup> Crude rate ratio, from the published rates of the composite outcome minus deaths (1.63 versus 1.47 per 100 person-years).
<sup>c</sup> 0.48 deaths per 100 person-years on treatment, divided by 0.92 in the propensity-matched cohort as a whole, (788 + 1,242) / (165,116 + 55,768) × 100.

When illness prompted stopping (scenario B), the published time split gave a median hazard ratio for death of 2.74 (2.08 with the first-visit rule), and the oracle time split 4.03. Misclassification of the date of stopping by infrequent visits diluted the contrast. With accurate dates, as in the oracle time split, the hazard ratio was closer to the published 4.81. The lagged time split did not remove the bias (1.78, or 2.16 with the first-visit rule), because the illness that prompts stopping raises the death rate for years, not weeks. The retrospective rule gave 0.84, its immortal time bias offsetting the reverse causation. With the published time split, the hazard ratio for non-fatal MI or stroke remained near 1 (0.98). The death rate in on-treatment person-time was 57% of that in the analysed cohort, against 89% in scenario A (below 100% only because off-treatment time comes later in follow-up, when the death rate is higher) and 52% in the published study, because people about to die had been moved off the drug. With a drug that does nothing, sick stopping reproduced each of the three features of the published data, a large hazard ratio for death, an implausibly healthy on-treatment group, and no excess of non-fatal events.

## Discussion

The study of GLP-1 RA discontinuation that we examined (3) reported an association that is incompatible with the randomised evidence, concentrated in all-cause death and accompanied by an implausibly healthy comparison group. Each of these features is predicted by reverse causation, in which serious illness leads both to stopping the drug and to death, and each was reproduced by a simulation in which the drug had no effect. We do not claim that stopping a GLP-1 RA is harmless, as previous studies (7,8) suggest that its benefit is lost. Our claim is narrower. The published design (3) cannot separate two explanations for the excess deaths after stopping. One is the loss of the drug’s benefit and the other is the illness that led people to stop. Loss of the benefit seen in trials would raise mortality by only about 14% (1/0.88 = 1.14), a small part of a hazard ratio of 4.81, and no known withdrawal effect could supply the rest. Most of the excess is therefore more likely to reflect the reasons for stopping.

The comparison with our earlier paper is instructive (2). There, a design error, a time zero preceding the definition of exposure, laundered survival into the exposed group, and correcting the design removed the bias. Here the design avoided immortal time, and the worked example shows that the authors’ split of person-time is valid in the absence of time-varying confounding. Yet the result is no more credible, because the bias arises not from how time is counted but from *why* people change treatment. No allocation of person-time, no lag and no propensity score fixed at initiation can remove it. Immortal time bias is a self-inflicted design error that a target trial protocol prevents. Reverse causation is confounding that a protocol exposes but only measurement can address.

Each lesson has practical implications. Authors and reviewers should compare an estimate with the randomised evidence before interpreting it. Trials of GLP-1 RAs show a hazard ratio for death of 0.88. An observational hazard ratio of 4.81 for stopping is equivalent to 0.21 for continuing, and a gap this large should prompt a search for bias before any causal interpretation. For investigators, the estimand and the target trial should be written down before the data are analysed. Doing so for this question shows at once that comparability must be established at the moment of stopping, with confounders measured then. For everyone, a simulation in which the truth is known is a cheap test of whether a design can answer its question. The simulation here is revealing and helpful in avoiding inappropriate inferences. Outcomes chosen for their specificity provide a further check. If loss of cardiovascular protection is the mechanism, the excess after stopping should appear in MI, stroke and cardiovascular death. If illness that prompts stopping is the mechanism, it should appear mainly in other deaths, as the published composite suggests it did. A negative-control outcome extends this check (16). It is an outcome that the drug did not affect in its trials but that becomes more common as health declines, and people in declining health are also the people likely to stop the drug. For GLP-1 RAs, hospital admission for urinary tract infection is one candidate, although any such outcome should first be checked against the trial safety data. If stopping only removed the drug’s benefit, these outcomes would not rise after stopping. If they do rise, the excess points to the reasons for stopping, not to the loss of the drug.

Our analysis has limitations. The simulation is deliberately simple, with a single illness process, illustrative rather than estimated parameters and no measured confounders, and with dates of stopping misclassified by infrequent visits its hazard ratios for death were smaller than the published mortality HR of 4.81, although the oracle time split came close. The rates of non-fatal events derived from the published composite are approximate. Features of the real study that the simulation omits push in the same direction. These include the exclusion of 41,205 initiators for lack of follow-up or an unrenewed single prescription, possible under-recording of deaths among people who stop attending the clinic, and illnesses that kill within weeks of prompting discontinuation. We used published aggregate data, and individual data would allow direct tests, such as the distribution of time from discontinuation to death.

## Conclusion

An almost fivefold increase in total mortality after stopping a GLP-1 RA would require a withdrawal effect far larger than the drug’s benefit, for which there is no evidence. The pattern is that expected when deaths that follow illness-driven discontinuation are counted as consequences of the discontinuation. Checking estimates against randomised evidence, specifying the estimand and target trial in advance, and testing the design by simulation would have revealed the problem, and should be routine in observational studies of drug discontinuation.

## Data and code

All data are taken from published sources. The R code for the figures, tables and simulations is embedded in the source of this manuscript and is available, with further discussion, at https://brophyj.com/posts/2026-12-03-glp1-discontinuation/.

